# Association of electronic health record-documented childhood vaccination status with outcomes

**DOI:** 10.64898/2026.12.11.26370085

**Authors:** Ray Y. Chen, Christos Colovos, Sarmed Ashoo, Hongru Zhu, Xilun Chen, Kay Kaeun Ji, Jared C. Durieux, Benoit Corda

**Affiliations:** Meta Platforms, Inc., Menlo Park, CA; Florida State University College of Medicine, Tallahassee, FL; RWEpi, Stow, OH

## Abstract

This study describes associations of Complete vs Incomplete childhood vaccinations by age 2 with infections, sick visits, and autism diagnoses by ages 4, 6, and 12 in an electronic health record (EHR) dataset. We analyzed 50,728 children in a deidentified electronic health record database, comparing children with documentation of all 10 recommended vaccine types by age 2 with children with documented administration but missing 1 or more types. Outcomes through age 12 included infections and non-infection diagnoses; outpatient, emergency department-only, and acute inpatient pathways; orthopedic injuries (control); and autism diagnoses. Sensitivity analyses adjusted for pre-age-2 chart volume and health system, and acute inpatient stays were stratified by persistent complex chronic conditions. Incomplete vaccination documentation was associated with lower recorded odds of both infections and non-infections, consistent with fewer recorded visits overall. After chart-volume and health-system adjustment, outpatient odds remained lower and emergency department-only odds were slightly higher among Incomplete vaccinated children compared to Complete. Notably, acute inpatient odds were approximately double among Incomplete vaccinated children with persistent complex chronic conditions compared to Complete vaccinated children with these conditions. Autism diagnoses did not differ.

Childhood vaccination rates in the US have declined,^1^ partly due to parental concern about vaccine safety.^2,3^ This study describes associations of Complete vs Incomplete childhood vaccinations by age 2 with infections, sick visits, and autism diagnoses by ages 4, 6, and 12 in an electronic health record (EHR) dataset.

## Methods

The Protégé database, a de-identified EHR from 39 medium-to-large US health systems, was analyzed using Meta’s Muse artificial intelligence agent^4^ to select children born from 2010-2023 with ≥1 visit between day 42 and month 4, a corroborated encounter between ages 1-2, and survival to age 2 (+30-day window). At age 2, children were stratified by vaccination record as: 1) Complete: ≥1 documented administration of each of ten recommended vaccine types^5^: DTaP, Hib, PCV, influenza, HAV, HBV, IPV, MMR, varicella, and rotavirus; 2) Incomplete: documented administration but missing ≥1 type; 3) Refusal of all: parental refusal of all vaccines and no procedure-documented receipt; and 4) No data: vaccinations unknown.

Study endpoints were: deaths (counts only), infections, sick visits (outpatient [excludes well-child visits], emergency department [ED], or acute hospitalization [emergent-coded admission or ED-to-inpatient]), and autism diagnoses. Acute hospitalizations were stratified by children with/without complex chronic conditions (CCC).^6^ Orthopedic injuries, not expected to be affected by vaccination rates, served as a comparison. The primary objective evaluated these endpoints at ages 4, 6, and 12 years. For each follow-up period, we compared the odds of ≥1 event (Incomplete/Complete), adjusting for sex and birth year, with observation ending at the earliest of the recorded-age endpoint, death, last recorded encounter, or database cutoff. Because children with incomplete vaccinations had lower chart density and therefore fewer opportunities to accrue endpoints (chart-capture bias),^7^ and because of differences by health system, a sensitivity analysis adjusted for chart volume and system. Autism diagnoses are shown by Kaplan-Meier analysis. The Bluebonnet Ethical Review determined that analyses of the de-identified Protégé database are considered not human subjects research. See supplemental methods for more details.

## Results

The 50,728 eligible children were stratified by vaccination-documentation group (Table). Among the Complete and Incomplete cohorts only (22,699), 49.0% were Complete. The Complete cohort had more pre-age-2 encounter days (34 vs 31) and routine visits (4 vs 2), and more post-age-2 observation years (4.9 vs 3.6) and encounter days (36 vs 25). Incomplete children had significantly lower odds of infections (15%-18%) and non-infections (28%-50%) compared to Complete children, with the odds changing slightly when adjusted for chart volume and health system (Figure). For sick visits, Incomplete children had significantly lower odds of outpatient (42%-52%) and ED-only (20%-27%) visits. After adjustment, the outpatient difference was slightly altered and ED-only odds flipped to being marginally increased at all ages (8%-12%).

For acute hospitalizations, although the Incomplete had significantly higher odds overall (29%-34%), this was driven by children with CCC, who had 92%-106% increased adjusted odds compared to Complete with CCC. No significant increase was seen in children without CCC. There were no significant differences in orthopedic injuries or autism diagnoses between the two cohorts.

## Discussion

Among documented Complete vs Incomplete childhood vaccination cohorts by age 2, Incomplete children had significantly lower odds of all diagnoses, both infection and non-infection, during follow-up than Complete children. The fewer overall diagnoses in Incomplete children suggest that additional biases may explain the lower documentation, not that Incomplete children had lower infection rates than Complete children.

An acuity gradient increase was seen in sick visits. For lower-acuity outpatient-only sick visits, Incomplete children had significantly lower adjusted odds than Complete children. For ED-only visits, there was a slight but significant adjusted increase in visits among Incomplete. For higher-acuity acute hospitalizations, Incomplete children had significantly higher adjusted odds compared to Complete children, due to 92%-106% higher adjusted odds among children with CCC. This suggests that Incomplete vaccinated children may not see their doctor as much for less serious illnesses compared to Complete. Incomplete children with a CCC, however, have approximately double the odds of acute hospitalization compared to Complete children with a CCC. Autism diagnoses were not different between the two cohorts, consistent with previous results.^8,9^

A previous analysis of US data found lower incidence rate ratios (IRRs) of upper respiratory illness, fever, and pharyngitis among undervaccinated children, without reporting non-infectious diagnoses in comparison. They also reported lower IRR for outpatient visits (0.89, 0.89-0.90), marginally higher IRR for ED (1.03, 1.03-1.04), and significantly higher IRR for inpatient (1.21, 1.18-1.23; versus our acute inpatient), compared to children vaccinated on-time,^10^ strikingly similar to our analysis but without stratifying by CCC.

This analysis is limited by its retrospective, observational nature and other biases besides chart capture/documentation and health system may exist. Among children with persistent CCC, incomplete EHR vaccination documentation was associated with higher odds of a recorded acute inpatient event. Other factors, such as baseline illness burden and care outside the contributing system, may play a role.

## Data Availability

Data produced in the present study are not available.

## Acknowledgments

All authors declare no conflicts of interest.

---

**Table.** Cohort characteristics by vaccination-documentation group.

| **Characteristic** | **Complete** | **Incomplete** | **Refusal of all** | **No data (unknown)** |
|---|---|---|---|---|
| Children, n (%) | 11,131 (21.9) | 11,568 (22.8) | 102 (0.2) | 27,927 (55.1) |
| Female, n (%) | 5,096 (45.8) | 5,236 (45.3) | 44 (43.1) | 11,926 (42.7) |
| Endpoint-evaluable, n (%) | 10,864 (97.6) | 10,806 (93.4) | 86 (84.3) | 25,411 (91.0) |
| No usable follow-up after age 2, n (%) | 267 (2.4) | 762 (6.6) | 16 (15.7) | 2,516 (9.0) |
| Recorded deaths by age 12, n | 3 | 8 | 0 | 38 |
| Observation-volume characteristics |  |  |  |  |
| Encounter days before age 2, median (Q1-Q3) | 34 (25-47) | 31 (21-45) | 22 (14-35) | 14 (7-26) |
| Routine visit days before age 2, median (Q1-Q3) | 4 (2-6) | 2 (1-4) | 2 (0-5) | 0 (0-0) |
| Observation years after age 2 (to age-12 endpoint), median (Q1-Q3) | 4.9 (2.7-7.7) | 3.6 (1.9-6.2) | 2.7 (1.6-5.7) | 4.4 (2.1-7.4) |
| Encounter days after age 2 (descriptive), median (Q1-Q3) | 36 (17-68) | 25 (11-53) | 13 (5-40) | 15 (6-36) |
| Complex chronic condition characteristics |  |  |  |  |
| Complex chronic condition before age 2, n (%) | 1,948 (17.5) | 2,225 (19.2) | 14 (13.7) | 6,509 (23.3) |
| ≥2 complex chronic condition categories, n (%) | 421 (3.8) | 666 (5.8) | 3 (2.9) | 2,402 (8.6) |
| ≥3 complex chronic condition categories, n (%) | 160 (1.4) | 300 (2.6) | 1 (1.0) | 1,242 (4.4) |

Notes: Groups are documentation-defined, not necessarily true vaccination states. The final column pools vaccination states in unknown distribution. Percentages in the Children row are shares of the full cohort; percentages in all other rows are within-group percentages. Complete means at least one documented administration of each of the ten vaccine types (DTaP, Hib, PCV, influenza, HAV, HBV, IPV, MMR, varicella, rotavirus) documented by age 2 (+30 days), regardless of within-schedule timing; it is not series completion. Observation after age 2 is measured from age 2 (+30 days) to the earliest of last recorded encounter, recorded death, age endpoint (4, 6, or 12 years), or the 4 June 2026 snapshot. Complex chronic conditions used the study pediatric codeset and required persistence: diagnoses in the same condition category on at least two distinct pre-age-2 dates, at least one after the neonatal window. Transient codes never qualified; condition categories could overlap. Encounter days are distinct calendar days with at least one recorded encounter of any type. Routine visit days are days meeting the study routine-visit definition: an ambulatory encounter with a well-child diagnosis (Z00.110, Z00.111, Z00.12, Z00.121, Z00.129) or preventive visit procedure (99381-99384, 99391-99394) and no other diagnosis recorded that day; days with both routine and sick content count as sick, not routine.

**Figure.**
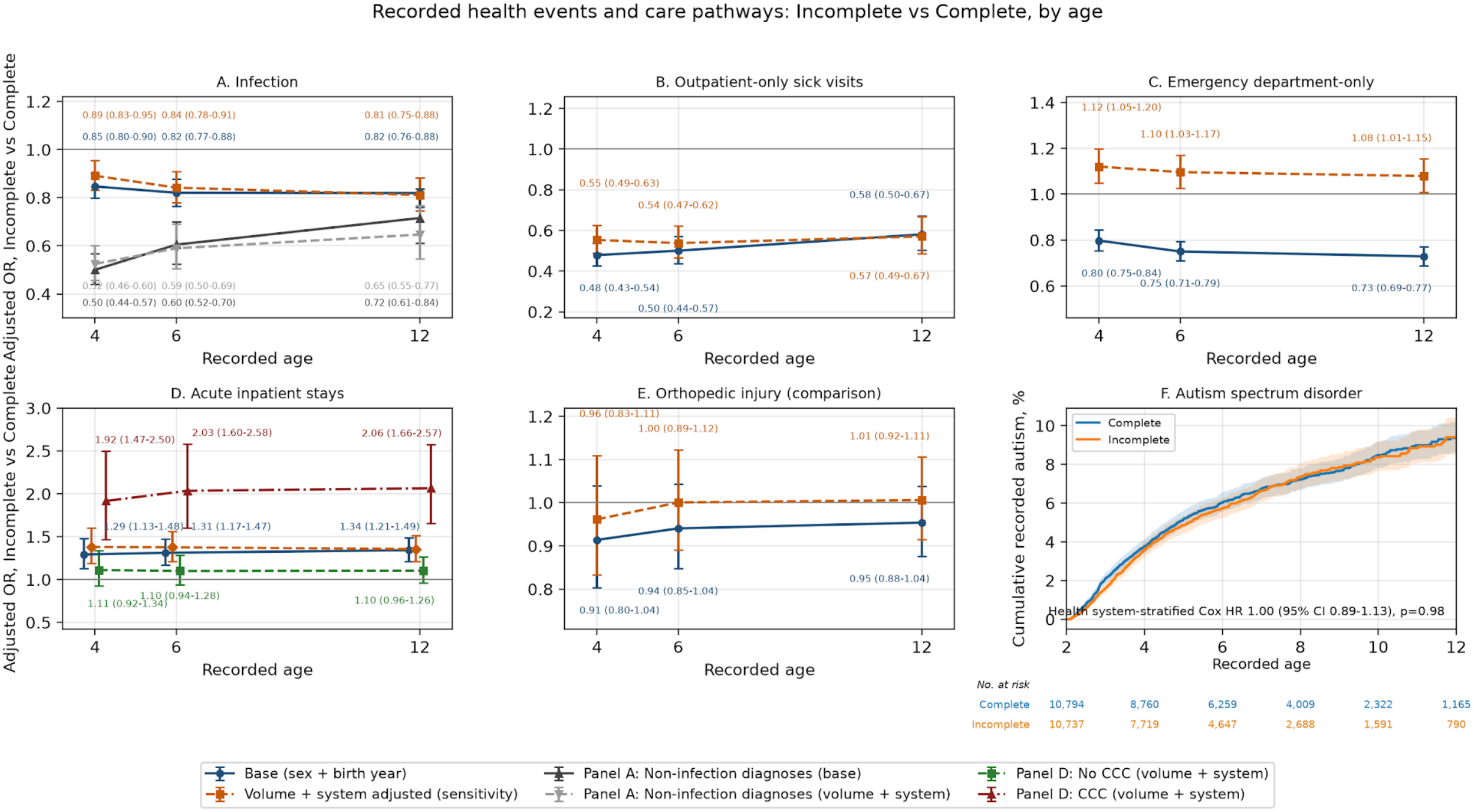
Recorded health events and care pathways: Incomplete vs Complete, by age. Figure. Recorded health events and care pathways: Incomplete vs Complete, by age. Adjusted odds ratios (95% CIs) compare children with incomplete documented vaccinations by age 2 (Incomplete) with documentation of all ten vaccine types (Complete), under the base model (adjusted for sex and single-year birth year; solid) and the sensitivity model (pre-age-2 encounter days and routine visit days, banded, plus health-system fixed effects; dashed; 18 health systems in the analyzed cohorts; 99.8% of children assigned). Panel A shows recorded infections and, as the comparator, any non-infection diagnosis recorded in the electronic health record under the same models; the deficit for non-infection diagnoses is larger than for infections at each age on the adjusted odds scale (age-12 sensitivity estimates 0.65 vs 0.81), indicating that the infection contrast reflects a general recording gradient rather than an infection-specific difference. Panels B and C stratify sick-visit days by the highest care level recorded from the visit date through 3 days after: outpatient only (no emergency department [ED] or inpatient-coded record) and ED-only (ED record within 3 days, without an inpatient-coded record). Panel D shows acute inpatient stays: sick-visit days with an emergent-coded inpatient record within 3 days, or ED and inpatient records within that window regardless of admission-type coding (which may occur on the same day; 768 Complete and 892 Incomplete by age 12; pooled sensitivity odds ratios 1.38, 1.38, and 1.35), stratified by pre-age-2 complex chronic condition (CCC) because the association differed by CCC status (age-12 interaction p<0.001). This stratification was a descriptive sensitivity analysis prompted by review. The broader inpatient, institutional consult, or observational stay tier (all such pathways, not just acute) was not significant after chart volume and health-system adjustment (age-12 odds ratio 1.05, 95% CI 0.98-1.13). Panel E shows orthopedic injuries (comparison outcome). Panel F shows the cumulative percentage with a first qualifying autism spectrum disorder (ASD) diagnosis date (ICD-10 F84 excluding F84.2; ICD-9 299 excluding 299.1) in electronic health record diagnoses, from age 2 (+30 days) in children classified at age 2 with no earlier qualifying code, Kaplan–Meier with 95% confidence shading and censoring at last recorded contact, recorded death, or the age-12 endpoint. The display uses each child’s first qualifying diagnosis date without requiring pair completion or note corroboration. Cumulative incidence by age 12 is 9.4% in both groups (health system-stratified Cox hazard ratio 1.00, 95% CI 0.89-1.13; proportional-hazards test for the group term p=0.54), which does not establish equivalence. Estimates are associations between vaccination documentation and recorded events, not necessarily effects of vaccination.

## Notes

### Competing Interest Statement

The authors have declared no competing interest.

### Author Declarations

The Bluebonnet Ethical Review determined that analyses of the de-identified database are considered not human subjects research.

