## Supplemental Methods for "Association of electronic health record-documented childhood vaccination status with outcomes"

**Data source.** Protégé is a de-identified electronic health record (EHR) and claims database (39 United States health systems; 21 in this cohort); snapshot 4 June 2026. Birth dates are de-identified to 1 January of the recorded year (recorded ages).

**Cohort.** Children born 2010–2023, alive at age 2 (+30 days), with ≥1 encounter from birth +42 days through +4 months and a corroborated encounter between ages 1 and 2 (+30 days): 50,728 children (47,167 with post-age-2 observation).

**Vaccination-record groups.** Complete and Incomplete vaccination documentation were defined using structured procedure records at age 2 (+30 days). Each distinct procedure code and its recorded description were adjudicated together: combinations credit every component (Pentacel always credits Haemophilus influenzae type b; the combined measles, mumps, rubella, and varicella vaccine credits both components); pediatric formulations credit; adult/non-study/administration-only do not. Complete (n = 11,131): ≥1 credited administration of each of ten types (diphtheria, tetanus, and acellular pertussis; Haemophilus influenzae type b; pneumococcal conjugate; influenza; hepatitis A; hepatitis B; inactivated poliovirus; measles, mumps, and rubella; varicella; rotavirus) by age 2 (+30 days); not necessarily series completion. Incomplete (n = 11,568): one to nine types documented by age 2 (+30 days). The focused comparison was selected after results were examined. Refusal of all (n = 102; 86 evaluable): repeated refusal/unvaccinated-status note documentation spanning ≥90 days before age 2, with no credited or credible note-documented administration. Refusal is counts-only. No data (n =

27,927): no credited administration; pools true states, not interpreted as unvaccinated. Groups describe documentation, not verified vaccination.

**Outcomes and follow-up.** Outcomes were counted from age 2 (+30 days) to ages 4, 6, and 12, ending at the earliest of age endpoint, death, last encounter, or snapshot. Deaths are counts only. Infections used recorded diagnosis families: 48 study families by exact code; purely acute International Classification of Diseases, Tenth Revision families (A00–A09; A37, A38, A46; B01, B02, B05, B06, B08, B09, B26, B34; G00; J00–J06, J09–J22; L03, L04, L08; N10, N39.0); 238 additional recorded codes completing those families; and 186 acute codes from the protocol's intended list, erroneously omitted at codeset assembly. Coronavirus disease 2019 (most children were born before 2020), organism-as-cause, symptom, and screening/history codes are excluded (J35.1–J35.3 exclusion: no material change). Chronic families: at most one episode; others chain on 30-day gaps (365 days for mycobacterial families). Endpoint: ≥1 episode by age endpoint. Sick visits are child-days with an encounter and same-day corroborator that are not routine days (ambulatory encounter with well-child diagnosis Z00.110/Z00.111/Z00.12/Z00.121/Z00.129 or preventive procedure 99381–99384/99391–99394 and no other diagnosis; routine-plus-sick counts as sick). Each sick-visit day was tiered by the highest care level through 3 days after: outpatient-only, emergency department (ED)-only (ED record; no inpatient, institutional consult, or observational stay record), or inpatient-escalated (inpatient, institutional consult, or observational stay record). Panel D reports acute inpatient stays within the 3-day sick-visit window: an emergent-coded inpatient record, including direct emergent admissions, or ED and inpatient records within that window regardless of admission-type coding, which may occur on the same day. Panel A comparator: any non-infection EHR diagnosis (claims excluded) after age 2 (+30 days). Autism used qualifying diagnosis dates (Tenth Revision F84 excluding F84.2; Ninth Revision 299 excluding 299.1). The figure shows first diagnosis dates from age 2 (+30 days), no earlier code. Orthopedic injury (study injury codeset, orthopedic subtype) is the comparison outcome.

**Table descriptors.** Complex chronic conditions used the study codeset based on the Feudtner pediatric CCC classification, version 2 International Classification of Diseases, Tenth Revision code list (2,746 code-category rows) plus 146 study-added rows. Its categories are respiratory; cardiovascular; neurologic or neuromuscular; hematologic or immunologic; metabolic; gastrointestinal; renal or urologic; malignancy; other congenital or genetic; premature or neonatal; technology dependence (for example tracheostomy, gastrostomy, implanted device, dialysis, or ventilator dependence); and transplant status. No premature or neonatal codes occurred in the EHR diagnosis source, leaving 11 observed categories. A category required persistence: codeset diagnoses in that category on at least two distinct pre-age-2 dates, at least one after the neonatal window, defined as 14 days after the first corroborated eligibility encounter from 42 days through 4 months, or birth plus 70 days if none (10,696 children). Transient codes never qualified; categories could overlap.

**Analysis.** Binary logistic regression for each outcome and age endpoint in Complete and Incomplete children only (Incomplete versus Complete; No data and Refusal excluded), adjusted for sex and birth year; Wald 95% confidence intervals. The sensitivity model adds pre-age-2 encounter days (0–9, 10–19, 20–39, 40 or more), routine visit days (0, 1, 2–3, 4–5, 6 or more), and a separate indicator for each health system. Panel D was additionally stratified by CCC status, without category adjustment in the figure. Health systems with no events in a fitted stratum contributed no information and were omitted from that fit. Stratification was prompted by review and the group-by-CCC interaction. Each clinical note identifies the contributing health system. A child was assigned to the system contributing the most pre-age-2 notes; 95.9% of assigned children had all such notes from one system. There were 21 systems (18–9,020 children each; 50,084/50,728 assigned; Complete share among Complete and Incomplete children ranged from 0%–82.3% across 18 systems); sensitivity models included assigned Complete and Incomplete children ($n = 21,635$). Autism: Kaplan–Meier/Cox from age 2 (+30 days) to first qualifying EHR diagnosis date (censoring at last contact, death, or age 12), adjusted for sex and birth year, stratified by health system. Evidence Architecture guided our epidemiologic and statistical review.

**Limitations.** Documentation and capture bias may remain despite adjustment. Last-contact censoring may be informative. January-1 birth dates favor some true birth months in eligibility.
